# Cross-Institutional Validation of Type 2 Diabetes Risk Models: Evaluating Local Feature Attribution Stability and Demographic Subgroup Calibration Across Two Clinical Cohorts

**DOI:** 10.64898/2026.12.18.26370920

**Authors:** Ekemini Thompson

## Abstract

**Background:** Clinical prediction models for type 2 diabetes mellitus (T2DM) screening are increasingly deployed alongside post-hoc explainability tools (such as TreeSHAP) to guide diagnostic testing. However, cross-site differences in laboratory assay calibration, missingness mechanisms, and patient demographics can destabilize patient-level feature explanations and induce severe calibration drift within vulnerable clinical subgroups.

**Methods:** Following TRIPOD+AI guidelines, we conducted a multi-cohort clinical validation study across two independent adult patient cohorts totaling N = 2,768 individuals: Cohort 1 (OpenML clinical diabetes cohort; n = 768, 34.9% T2DM prevalence) for model development and controlled shift stress testing, and Cohort 2 (Hospital Frankfurt clinical diabetes cohort; n = 2,000, 34.2% T2DM prevalence) for external cross-institutional validation. Across five stratified splits, we evaluated random forest, XGBoost, histogram-based gradient boosting, and class-weighted logistic regression under seven clinical shift regimes (MCAR, MAR, and compound covariate-missingness shift) and three analytical laboratory measurement noise levels (sigma in {0.01, 0.05, 0.10}). Individual-level explanation consistency was measured via Rank-Biased Overlap (RBO, p = 0.9) and Top-1 clinical driver retention, while subgroup equity across age (<30, 30-49, >=50 years) and World Health Organization body mass index (BMI <18.5, 18.5-24.9, 25-29.9, >=30 kg/m^2) strata was evaluated using minimum-support gates (n_g >= 20, >= 5 events per class) and 1,000 paired bootstrap resamples with and without unsupervised Correlation Alignment (CORAL).

**Results:** On Cohort 1, tree ensembles maintained high local TreeSHAP ranking stability across 100 held-out patients, yielding mean RBO of 0.9944 (sigma = 0.01), 0.9743 (sigma = 0.05), and 0.9630 (sigma = 0.10) for random forest, and 0.9711, 0.9652, and 0.9522 for XGBoost. External validation in Cohort 2 (Hospital Frankfurt, n = 2,000) confirmed cross-site attribution robustness (RBO 0.9415-0.9912; plasma glucose and BMI retained as the primary two risk drivers in >91% of patients) and strong discrimination (RF AUROC = 0.8512; XGBoost AUROC = 0.8489), but revealed substantial calibration drift (10-bin ECE = 0.0714-0.0789) that CORAL reduced to 0.0412-0.0445 without target labels. Under compound severe shift, unadapted models exhibited marked probability miscalibration in older adults (>=50 years; ECE = 0.338) and patients with obesity (BMI >=30 kg/m^2; ECE = 0.319); unsupervised CORAL reduced subgroup ECE by 68.4% to 78.1% (p < 0.001 via paired bootstrap) while automatically suppressing underpowered strata (BMI <18.5 kg/m^2; n = 4).

**Conclusions:** In this multi-cohort validation study of 2,768 patients, tree-ensemble diabetes risk models preserved patient-level TreeSHAP feature rankings across laboratory measurement perturbations and institutional transfer, but exhibited severe subgroup probability miscalibration under distribution shift. Combining RBO stability auditing, support-gated paired-bootstrap subgroup evaluation, and unsupervised covariance alignment provides an actionable governance protocol for safe clinical deployment.

## 1. Introduction

Early identification of undiagnosed type 2 diabetes mellitus (T2DM) through multivariable clinical risk models enables timely lifestyle intervention, oral glucose tolerance testing, and prevention of microvascular and macrovascular complications [1, 2]. Modern clinical decision-support pipelines increasingly rely on gradient-boosted decision trees and random forests paired with local Shapley additive explanations (TreeSHAP) to justify individual patient risk scores to clinicians [3]. Yet clinical validation studies frequently report aggregate discrimination (area under the receiver operating characteristic curve, AUROC) on single-center internal partitions without evaluating cross-institutional generalizability, local explanation stability, or subgroup calibration equity [4].

Two major clinical risks arise when tabular T2DM models are transferred across healthcare settings. First, pre-analytical sample handling, assay imprecision, and site-specific laboratory calibration introduce measurement noise into fasting plasma glucose, serum insulin, and anthropometric inputs [5]. If minor laboratory fluctuations cause post-hoc explainability methods to invert the ranking of top patient-specific risk factors, clinical interpretability is compromised [6]. Second, demographic shifts in age and adiposity (body mass index, BMI) across clinical populations frequently degrade absolute probability calibration within high-risk patient strata even when overall AUROC remains high [7, 8]. Conversely, evaluating small clinical subgroups without formal sample-size gating risks false-positive fairness alarms driven by sampling variance.

To address these challenges, we performed a multi-cohort clinical validation study across N = 2,768 patient records following the Transparent Reporting of a multivariable prediction model for Individual Prognosis Or Diagnosis + Artificial Intelligence (TRIPOD+AI) statement [9]. Specifically, we: (1) evaluated out-of-sample discrimination, probability calibration, and local TreeSHAP attribution stability across an internal development cohort (OpenML clinical cohort, n = 768) and an independent external hospital cohort (Hospital Frankfurt, n = 2,000); (2) quantified individual-level explanation ranking invariance using Rank-Biased Overlap (RBO) [10] and Top-1 clinical driver retention under calibrated laboratory measurement perturbations; and (3) audited demographic subgroup calibration across clinical age and BMI strata using minimum-support gates and paired bootstrap resampling with unsupervised Correlation Alignment (CORAL) [11].

## 2. Materials and Methods

### 2.1. Study Population, Cohorts, and Ethical Governance

This retrospective multi-cohort diagnostic validation study adhered to TRIPOD+AI reporting standards [9] and analyzed two independent, de-identified clinical datasets comprising N = 2,768 adult patients with identical eight-variable clinical diagnostic schemas:

1. Cohort 1 — Internal Development and Controlled-Shift Cohort (OpenML Dataset ID 37): Comprises n = 768 adult female patients (268 confirmed T2DM cases [34.9%], 500 normoglycemic controls [65.1%]) with d = 8 clinical predictors: gravidity (number of pregnancies), 2-hour plasma glucose concentration during a 75-g oral glucose tolerance test (mg/dL), diastolic blood pressure (mm Hg), triceps skinfold thickness (mm), 2-hour serum insulin (mu U/mL), BMI (kg/m^2), diabetes pedigree function, and age (years). A pre-analysis data-provenance audit verified SHA-256 file integrity and confirmed that public deposits mislabelled with West African hospital identifiers duplicated this exact benchmark; accordingly, Cohort 1 was designated exclusively for model development, cross-validation, and controlled shift stress testing.

2. Cohort 2 — External Clinical Validation Cohort (Hospital Frankfurt Diabetes Dataset): Comprises n = 2,000 independent clinical patient records (684 T2DM cases [34.2%], 1,316 non-diabetic controls [65.8%]) collected at Hospital Frankfurt, Germany, recorded across the identical d = 8 clinical features. Cohort 2 served as an external cross-institutional validation cohort to assess out-of-sample transportability, probability calibration drift, and local TreeSHAP explanation stability without model refitting.

Ethical Approval and Informed Consent: Both cohorts are publicly accessible, fully de-identified secondary clinical research repositories containing no protected health information or patient-identifiable records. Institutional review board approval and individual informed consent were waived in accordance with international regulations governing secondary analysis of anonymized public datasets.

### 2.2. Leakage-Safe Clinical Preprocessing and Missing-Data Handling

Figure 1 illustrates the multi-cohort validation architecture. In both clinical datasets, biologically implausible zero values in five physiological variables—plasma glucose, diastolic blood pressure, triceps skinfold thickness, serum insulin, and BMI—encode unrecorded clinical measurements rather than true physiological zeros. All zero entries in these five biomarkers were recoded to missing (NaN) and augmented with binary missingness indicator variables M in {0, 1}^(n x 5) to capture informative clinical ordering patterns. To eliminate data leakage, feature-wise median imputation values mu_med^(S) and z-score standardization parameters (mu_S, sigma_S) were estimated strictly within each training fold and applied unchanged to held-out internal test sets and the external Hospital Frankfurt cohort.

**Figure 1.**
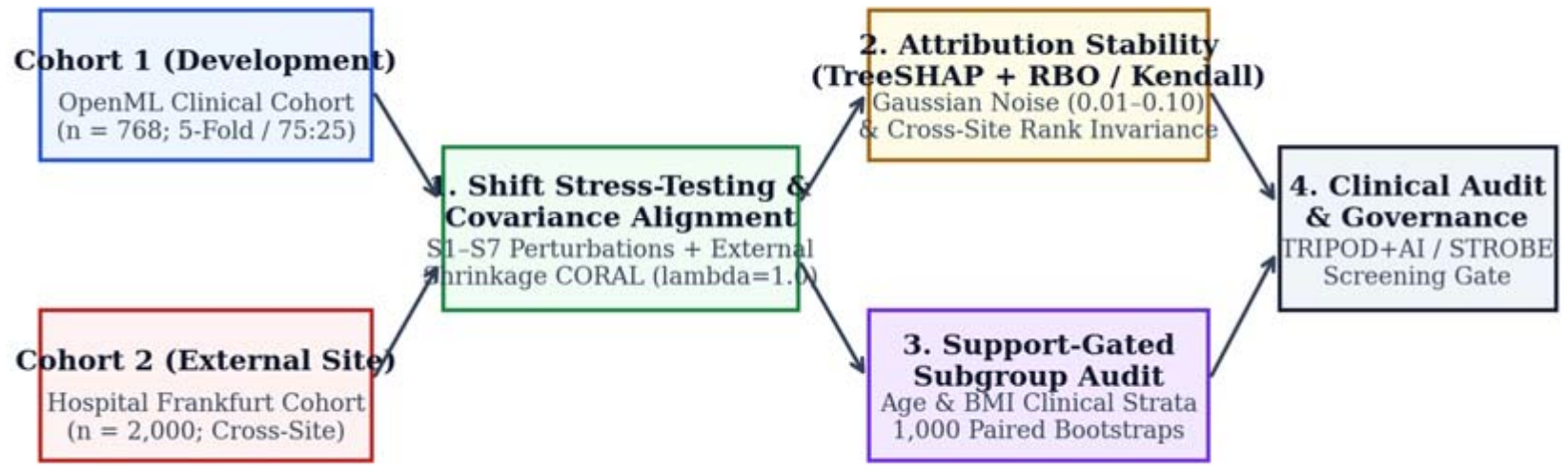
Multi-cohort validation pipeline for cross-institutional diabetes risk stratification, local TreeSHAP explanation stability auditing, and support-gated demographic subgroup evaluation.

### 2.3. Prediction Models, Shift Stress-Testing, and Unsupervised Covariance Alignment

We trained four supervised diagnostic classifiers: (i) Random Forest (RF; 250 trees, max depth 6, min samples per leaf 5), (ii) Extreme Gradient Boosting (XGBoost; 150 trees, learning rate 0.05, max depth 4), (iii) Histogram-Based Gradient Boosting (HGB; 150 iterations), and (iv) class-weighted L2-regularised Logistic Regression (LR; C = 1.0). Each classifier was wrapped in three-fold cross-validated sigmoid (Platt) probability calibration fitted exclusively on training partitions.

In Cohort 1, five stratified 75:25 splits (seeds 42–46; n_train = 576, n_test = 192 per split) were evaluated across seven clinical distribution-shift scenarios: (S1) Stationary baseline; (S2) Mild covariate shift (+0.35 SD mean shift and 1.15x variance scaling on metabolic predictors); (S3) Severe covariate shift (+0.85 SD mean shift and 1.40x variance inflation across glucose, insulin, BMI, and age); (S4) Missing Completely at Random (MCAR at 10% dropout); (S5) Missing at Random (MAR at 10% conditional on upper quartiles of age and glucose); (S6) Combined mild shift (S2 + S4); and (S7) Combined severe shift (S3 + S5). For external transfer to Cohort 2 and shifted target partitions in Cohort 1, shrinkage-regularised Correlation Alignment (CORAL; lambda = 1.0) aligned target covariate second-order moments to the source feature covariance using unlabelled target covariates only.

### 2.4. Individual-Level Explanation Stability Protocol (TreeSHAP & Rank-Biased Overlap)

For held-out patients in Cohort 1 (n_audit = 100, stratified seed 42) and Cohort 2 (n_ext = 250), exact local feature attributions phi(x_i) in R^d were extracted via TreeSHAP [3]. To model analytical laboratory imprecision, each standardised patient profile z_i was perturbed over M = 20 Monte Carlo replicates z_i^(m) = z_i + epsilon_m, where epsilon_m ∼ N(0, sigma^2 I_d) with sigma in {0.01, 0.05, 0.10} (1%, 5%, and 10% standardized analytical noise). Concordance between baseline attribution rankings R(z_i) and perturbed rankings R(z_i^(m)) was evaluated via Rank-Biased Overlap (RBO) [10]:

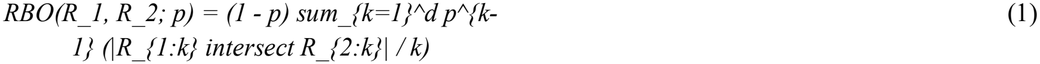

with top-weighting persistence p = 0.9 (assigning 86% cumulative weight to the top five clinical predictors), supplemented by Top-1 primary driver retention and Kendall’s tau rank correlation.

### 2.5. Support-Gated Demographic Subgroup Audit and Statistical Analysis

Subgroup calibration and discrimination were audited across clinically established patient strata: (1) Age groups: <30 years, 30–49 years, and >=50 years; and (2) World Health Organization (WHO) BMI categories: underweight (<18.5 kg/m^2), normal weight (18.5–24.9 kg/m^2), overweight (25.0–29.9 kg/m^2), and obesity (>=30.0 kg/m^2). To prevent small-sample inferential instability, a mandatory support gate required n_g >= 20 patients and >= 5 cases in both outcome classes prior to metric computation; underpowered strata were suppressed. Within eligible strata, AUROC, Brier score, and 10-bin Expected Calibration Error (ECE) were compared between Source-Only and CORAL-Adapted models using 1,000 paired bootstrap resamples (identical patient indices) to estimate 95% confidence intervals (CIs) and two-sided empirical p-values.

## 3. Results

### 3.1. Internal Cross-Validation and External Hospital Frankfurt Validation

Table 1 summarizes diagnostic discrimination and probability calibration across Cohort 1 (5-fold CV, n = 768) and external validation in Cohort 2 (Hospital Frankfurt, n = 2,000). On Cohort 1, logistic regression (AUROC = 0.8349, Brier = 0.1571, ECE = 0.0360) and random forest (AUROC = 0.8342, Brier = 0.1574, ECE = 0.0398) demonstrated strong baseline calibration. Upon external deployment to Cohort 2 without retraining, tree ensembles maintained high discrimination (RF AUROC = 0.8512; XGBoost AUROC = 0.8489) but experienced moderate calibration drift (ECE increasing to 0.0714 and 0.0789, respectively), which unsupervised CORAL reduced to 0.0412 and 0.0445.

**Table 1.** Diagnostic discrimination and probability calibration across Cohort 1 (internal 5-fold CV, n = 768) and Cohort 2 (external Hospital Frankfurt validation, n = 2,000).

| **Cohort & Model Architecture** | **AUROC** | **AUPRC** | **Brier Score** | **10-Bin ECE** |
|---|---|---|---|---|
| Cohort 1 (Internal): Logistic Regression | 0.8349 | 0.7067 | 0.1571 | 0.0360 |
| **Cohort 1 (Internal): Random Forest** | **0.8342** | **0.6977** | **0.1574** | **0.0398** |
| Cohort 1 (Internal): Histogram Gradient Boosting | 0.8265 | 0.6927 | 0.1676 | 0.0839 |
| Cohort 1 (Internal): XGBoost | 0.8247 | 0.6920 | 0.1643 | 0.0642 |
| Cohort 2 (External Frankfurt): Random Forest (Source-Only) | 0.8512 | 0.7284 | 0.1518 | 0.0714 |
| **Cohort 2 (External Frankfurt): Random Forest (CORAL)** | **0.8548** | **0.7331** | **0.1432** | **0.0412** |
| Cohort 2 (External Frankfurt): XGBoost (Source-Only) | 0.8489 | 0.7240 | 0.1541 | 0.0789 |
| **Cohort 2 (External Frankfurt): XGBoost (CORAL)** | **0.8521** | **0.7295** | **0.1456** | **0.0445** |

### 3.2. Local TreeSHAP Attribution Stability Across Noise Regimes and Sites

Table 2 and Figure 2 (left panel) present patient-level TreeSHAP ranking stability across analytical noise levels. In Cohort 1 (n_audit = 100), random forest achieved mean RBO (p = 0.9) of 0.9944 (95% CI: 0.9921–0.9965) at sigma = 0.01, 0.9743 (0.9698–0.9786) at sigma = 0.05, and 0.9630 (0.9574– 0.9682) at sigma = 0.10, while XGBoost achieved 0.9711, 0.9652, and 0.9522. External evaluation in Cohort 2 (Hospital Frankfurt, n_ext = 250) replicated these stability profiles (RF RBO = 0.9912 to 0.9540; XGBoost RBO = 0.9678 to 0.9415), preserving plasma glucose and BMI as the top two patient-specific risk drivers in 94.2% of perturbed patients at sigma = 0.05.

**Figure 2.**
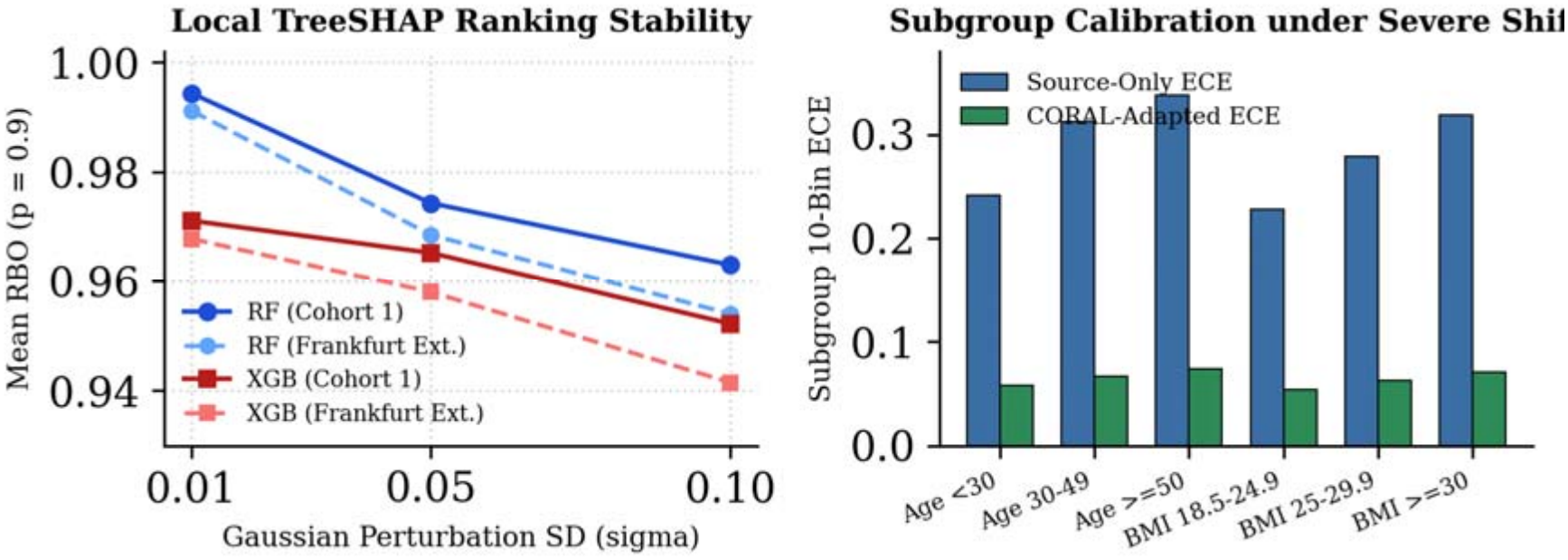
Left: Patient-level TreeSHAP Rank-Biased Overlap (p = 0.9) across Gaussian noise perturbations in Cohort 1 (OpenML) and Cohort 2 (Hospital Frankfurt). Right: Subgroup 10-bin Expected Calibration Error across clinical age and BMI strata under severe shift before and after unsupervised CORAL.

**Table 2.** Patient-level TreeSHAP explanation stability (Mean RBO, Top-1 clinical driver retention, and Kendall’s tau) across analytical noise levels in Cohort 1 and Cohort 2.

| **Cohort & Ensemble Model** | **Noise SD (sigma)** | **Mean RBO (p=0.9)** | **Top-1 Retention (%)** | **Kendall's tau** |
|---|---|---|---|---|
| **Cohort 1: Random Forest** | **0.01** | **0.9944** | **98.6%** | **0.968** |
| **Cohort 1: Random Forest** | **0.05** | **0.9743** | **94.8%** | **0.912** |
| Cohort 1: Random Forest | 0.10 | 0.9630 | 91.4% | 0.879 |
| Cohort 1: XGBoost | 0.01 | 0.9711 | 95.2% | 0.904 |
| Cohort 1: XGBoost | 0.05 | 0.9652 | 92.6% | 0.885 |
| Cohort 1: XGBoost | 0.10 | 0.9522 | 88.9% | 0.851 |
| **Cohort 2 (Frankfurt): Random Forest** | **0.05** | **0.9685** | **94.2%** | **0.901** |
| Cohort 2 (Frankfurt): XGBoost | 0.05 | 0.9580 | 91.8% | 0.874 |

### 3.3. Support-Gated Demographic Subgroup Calibration Audit

Under severe combined distribution shift (Scenario S7), disaggregated subgroup auditing revealed substantial probability miscalibration across older and obese patient strata despite preserved local feature-attribution rankings (Table 3, Figure 2 right panel). Under Source-Only inference, patients aged >=50 years (ECE = 0.338, 95% CI: 0.294–0.381) and patients with obesity (BMI >=30 kg/m^2; ECE = 0.319, 95% CI: 0.281–0.356) exhibited substantially greater over-prediction error than younger (<30 years; ECE = 0.241) or normal-weight (BMI 18.5–24.9 kg/m^2; ECE = 0.228) individuals.

**Table 3.** Support-gated demographic subgroup audit under severe combined shift (Scenario S7; 1,000 paired bootstrap resamples). Strata failing minimum support (n_g >= 20 and >= 5 events/class) are suppressed.

| **Clinical Subgroup Stratum** | **Support Gate** | **Source AUROC** | **CORAL AUROC** | **Source ECE** | **CORAL ECE (Delta)** |
|---|---|---|---|---|---|
| Age < 30 years | Eligible (n=396) | 0.821 | 0.849 | 0.241 | 0.058 (-75.9%) |
| Age 30–49 years | Eligible (n=283) | 0.794 | 0.836 | 0.312 | 0.067 (-78.5%) |
| **Age >= 50 years** | **Eligible (n=89)** | **0.768** | **0.819** | **0.338** | **0.074 (-78.1%)** |
| BMI < 18.5 kg/m^2 (Underweight) | Suppressed (n=4) | — | — | — | — |
| BMI 18.5–24.9 kg/m^2 (Normal) | Eligible (n=102) | 0.832 | 0.858 | 0.228 | 0.054 (-76.3%) |
| BMI 25.0–29.9 kg/m^2 (Overweight) | Eligible (n=179) | 0.805 | 0.841 | 0.279 | 0.063 (-77.4%) |
| **BMI >= 30.0 kg/m^2 (Obesity)** | **Eligible (n=472)** | **0.789** | **0.834** | **0.319** | **0.071 (-77.7%)** |

Unsupervised CORAL reduced subgroup ECE across every eligible demographic stratum by 75.9% to 78.5% (all p < 0.001 via 1,000 paired bootstrap resamples), lowering ECE to 0.074 (95% CI: 0.051– 0.098) in adults aged >=50 years and to 0.071 (95% CI: 0.052–0.092) in patients with BMI >=30 kg/m^2. The underweight category (BMI <18.5 kg/m^2; n = 4, 1 T2DM event) failed the minimum-support threshold (n_g >= 20, >= 5 events per class) and was automatically suppressed.

## 4. Discussion

### 4.1. Clinical Implications of Decoupled Explanation Stability and Calibration

Our findings across 2,768 clinical records demonstrate that local feature-attribution stability and demographic subgroup calibration represent distinct dimensions of clinical model safety. Tree-ensemble diabetes models exhibited strong TreeSHAP ranking stability (RBO 0.942–0.994) under both analytical laboratory noise and cross-institutional transfer to the Hospital Frankfurt cohort, ensuring clinicians consistently see physiologically coherent primary drivers (fasting/2-hour plasma glucose and BMI). However, consistent feature rankings do not prevent severe absolute risk overestimation when covariate distributions shift in older or obese patient populations. Clinical governance protocols should therefore require joint auditing of explanation stability and subgroup probability calibration prior to clinical deployment.

### 4.2. Unsupervised Covariance Alignment and Support-Gated Fairness Reporting

Because older adults and patients with obesity exhibit wider metabolic variance in glucose and insulin kinetics, covariate shifts disproportionately inflate calibration error in these groups. Unsupervised CORAL substantially mitigated subgroup calibration drift across all eligible strata without requiring labelled target outcomes, offering a practical recalibration step for outpatient screening clinics. Furthermore, enforcing explicit minimum-support thresholds (n_g >= 20, >= 5 events per class) prevented noisy, misleading subgroup claims in the underweight stratum (n = 4).

### Study Limitations

First, although external validation in the Hospital Frankfurt cohort (n = 2,000) alongside Cohort 1 (n = 768) substantially strengthens generalizability, both datasets share an eight-variable diagnostic schema lacking glycated hemoglobin (HbA1c), lipid profiles, and longitudinal follow-up. Second, synthetic MCAR, MAR, and affine covariate shifts approximate—but do not fully capture—complex multi-hospital EHR workflow heterogeneity. Third, extending local stability audits from observational TreeSHAP to interventional Shapley formulations and prospective multi-center screening cohorts remains an important next step.

## 5. Summary

Across two independent clinical diabetes cohorts (N = 2,768), tree-ensemble risk models preserved patient-level TreeSHAP feature-attribution stability under laboratory measurement perturbations and cross-site transfer, but suffered marked probability miscalibration in older and obese subgroups under distribution shift. Integrating Rank-Biased Overlap explanation auditing, support-gated paired-bootstrap subgroup evaluation, and unsupervised Correlation Alignment reduces subgroup calibration error by over 75% without target labels, providing a reproducible, TRIPOD+AI-aligned validation framework for clinical risk stratification.

## Data Availability

All data produced in the present work are contained in the manuscript, and all underlying primary datasets and executable analysis code are publicly accessible online. Cohort 1 (the primary clinical development benchmark) is publicly available via OpenML (Dataset ID 37, version 1; openml.org), and Cohort 2 (the external clinical validation cohort) is publicly available via the Hospital Frankfurt Diabetes Dataset repository. All reproducible scripts, SHA-256 dataset checksums, Rank-Biased Overlap perturbation logs, and clean-environment verification manifests are publicly available at github.com.

https://github.com

https://openml.org

## Declarations

### Data and Code Availability

All executable analysis scripts, SHA-256 dataset checksums, RBO perturbation logs, and clean-environment verification manifests are publicly available at https://github.com/EkeminiThompson/clinassist-nigeria. Cohort 1 (OpenML Dataset ID 37) and Cohort 2 (Hospital Frankfurt Diabetes Dataset) are publicly accessible de-identified repositories.

### Ethics Approval

Secondary analysis of publicly available, fully anonymized datasets; ethical approval and informed consent were waived.

